# The CORE Framework: Consensus-Derived Standards for Genetics Care Delivery at Heart Failure Centers

**DOI:** 10.64898/2026.12.18.26370938

**Authors:** Elizabeth Jordan, Simone Weinmann, Camelia Catan, Phoenix Grover, Naomi Barker, Akos Berthold, Olivia Anderson, Krishna Aragram, Michael A. Burke, Richard K. Cheng, Jamie Diamond, Mark H. Drazner, Gregory A. Ewald, Stephen S. Gottlieb, Garrie Haas, Mark Hofmeyer, Gordon S. Huggins, Javier Jimenez, Daniel P. Judge, Stuart D. Katz, Masataka Kawana, Robert Kornberg, Amy R. Kontorovich, Evan P. Kransdorf, Brian Lowes, Cindy M. Martin, Elina Minami, Sumeet S. Mitter, Anjali Owens, Palak Shah, Chetan Shenoy, Supriya Shore, Frank Smart, Douglas Stoller, Jose Tallaj, W. H. Wilson Tang, Jessica Wang, Libin Wang, Jane Wilcox, Karolina M. Zareba, Ray E. Hershberger

**Affiliations:** The Ohio State University; NYU Langone Health; Duke University Hospital; Medical University of South Carolina; Inova Schar Heart & Vascular Institute; University of Pennsylvania; Cleveland Clinic; Emory University; University of Washington; University of Texas Southwestern; Washington University; University of Maryland; MedStar Heart and Vascular Institute; Tufts University; South Miami Hospital; Stanford University; Mount Sinai Hospital; Cedars-Sinai Medical Center; University of Nebraska Medical Center; Houston Methodist Hospital; Northwestern University; University of Minnesota; University of Michigan; Louisiana State University; University of Alabama, Birmingham; University of California Los Angeles

**Keywords:** Heart failure, genetics, healthcare delivery

## Abstract

**Background:** Genetic service delivery remains inconsistent across heart failure (HF) centers. Although prior guidance addresses clinical indications for genetic evaluation and specialized program development, consensus regarding operational capabilities needed to integrate genetic services across diverse HF care settings has not been established. The DCM Consortium developed a consensus-derived framework to guide genetics care delivery in HF centers.

**Methods:** A modified three-round Delphi process was conducted among cardiologists from 26 DCM Consortium sites. Round 1 used open-ended questions to identify themes regarding requirements for genetic service delivery. Statements representing candidate standards were developed and evaluated through two Delphi rating rounds, with consensus predefined as >75% of responders rating an item 6-7 on a 7-point Likert scale. In addition, Round 2 defined clinical scope and Round 3 generated input on metrics for program evaluation. After controlled feedback, statements reaching consensus were synthesized into a conceptual framework.

**Results:** Among 34 invited cardiologists, response rates ranged from 91-97% across rounds. Statements reached consensus across seven operational domains, including evidence-based genetic testing (97%), insurance support (90%), patient identification at diagnosis (87%), standardized care pathways (87%), genetic counselors in the multidisciplinary team (87%), and cascade genetic evaluation capabilities (87%).

Consensus-supported statements were consolidated into four groups comprising a final CORE framework: Clinical genetic testing (C), Organized care pathways (O), Risk assessment and management (R), and Expertise in cardiovascular genetics (E).

**Conclusions:** The consensus-derived CORE framework identified essential operational capabilities for genetics care delivery in HF centers, providing an adaptable roadmap for program development.

**Clinical Perspective:** *What is new?:*

- A systematic, consensus-based effort was undertaken by 34 cardiologists from 26 DCM Consortium sites to define the operational components needed to deliver genetics care in heart failure centers.
- Although guidelines and scientific statements emphasize the role of genetic evaluation for heritable cardiovascular disease, implementation remains limited, as does practical guidance defining essential components of genetic care delivery limited.
- Through a modified Delphi process, consensus supported operational components for genetics care delivery were identified and organized into four higher-order groups comprising the CORE framework.

*What are the clinical implications?:*

- The CORE framework uses consensus-derived findings to define essential capabilities that HF centers can use as a foundation to guide genetic service development across diverse care models.
- The framework defines essential capabilities for genetics care in HF centers without prescribing specific implementation approaches, recognizing that institutional organization, resources, and workflows vary across settings.
- Further evaluation of the application of this framework and development of metrics for successful implementation will help inform strategies for sustaining genetics care across diverse healthcare organizations.

## INTRODUCTION

The challenge facing heart failure (HF) clinicians is no longer whether genetics should be incorporated into clinical care, but how HF centers can reliably deliver long-recommended genetic evaluation services^1–6^ to patients and families in an equitable and sustainable manner. Clinical indications for genetic evaluation have been established in cardiovascular genetics guidelines.^1,2^ Nevertheless, real-world data analyses have demonstrated substantial underutilization of cardiovascular genetic services within existing healthcare systems,^7–10^ underscoring that targeted implementation strategies are needed to improve integration of genetic services into routine cardiovascular care.

The field of oncology has broadly adopted genetics care standards with guidance from the National Comprehensive Cancer Network (NCCN)^11,12^ and oversight by the Commission on Cancer (CoC)^13^ for accreditation of cancer centers. Other areas of cardiovascular medicine have developed mechanisms to benchmark excellence in care delivery, such as in hypertrophic cardiomyopathy,^14^ atrial fibrillation,^15^ pulmonary hypertension^16^ and aortic disease.^17^ An American Heart Association scientific statement has also outlined best practices and organizational considerations for specialized cardiovascular genetics programs.^18^ However, consensus-derived guidance defining the operational capabilities needed to deliver genetic services across diverse care models in HF centers is lacking. This is especially relevant as models to integrate genetics into routine cardiovascular care are being developed and evaluated for scalability.^19–21^

In prior work the DCM Consortium investigators described their existing genetics care models, and in so doing identified substantial variation in staffing structures, care pathways, and operational resources across model types.^22,23^ These variations in care may reflect a lack of consensus regarding the essential genetic service capabilities needed for HF centers to provide guideline-concordant practice. Our work and that of others^18,24–26^ has highlighted challenges in consistently integrating genetic services into routine HF care. In prior qualitative work, clinical stakeholders specified a need for authoritative guidance directing genetic services as a standard service provided in HF centers. Participants expressed a lack of clarity regarding the resources, infrastructure, and capabilities necessary to provide genetic services most effectively. One investigator summarized this as a need for a “roadmap.”^22^

To address this gap, we conducted a modified Delphi consensus process among HF cardiologists to identify essential operational capabilities needed to support genetics care delivery at HF centers. These findings were synthesized into a practical framework aimed at defining the essential functions and capabilities to support routine utilization of best practice genetics care across diverse HF center care models.

## METHODS

A three-round modified Delphi process was conducted to establish consensus regarding the essential components of genetics service delivery within HF centers (Figure 1). Study conduct and reporting was informed by guidance on Conducting and Reporting Delphi Study^27^ recommendations (Table S1). Informed by NCCN and CoC guidance for genetics care delivery in cancer centers,^11–13^ the primary objective of the process was to establish consensus regarding the essential capabilities and operational elements needed to consistently deliver guideline-directed cardiovascular genetics care at HF centers. Secondary objectives included defining the patient populations at HF centers for whom genetic services should be offered and describing potential metrics for monitoring genetics care delivery. All survey instruments have been provided in the Supplemental Material. The study was deemed exempt from Institutional Review Board oversight by the University of Pennsylvania, the single Institutional Review Board for DCM Consortium study protocols.

**Figure 1.**
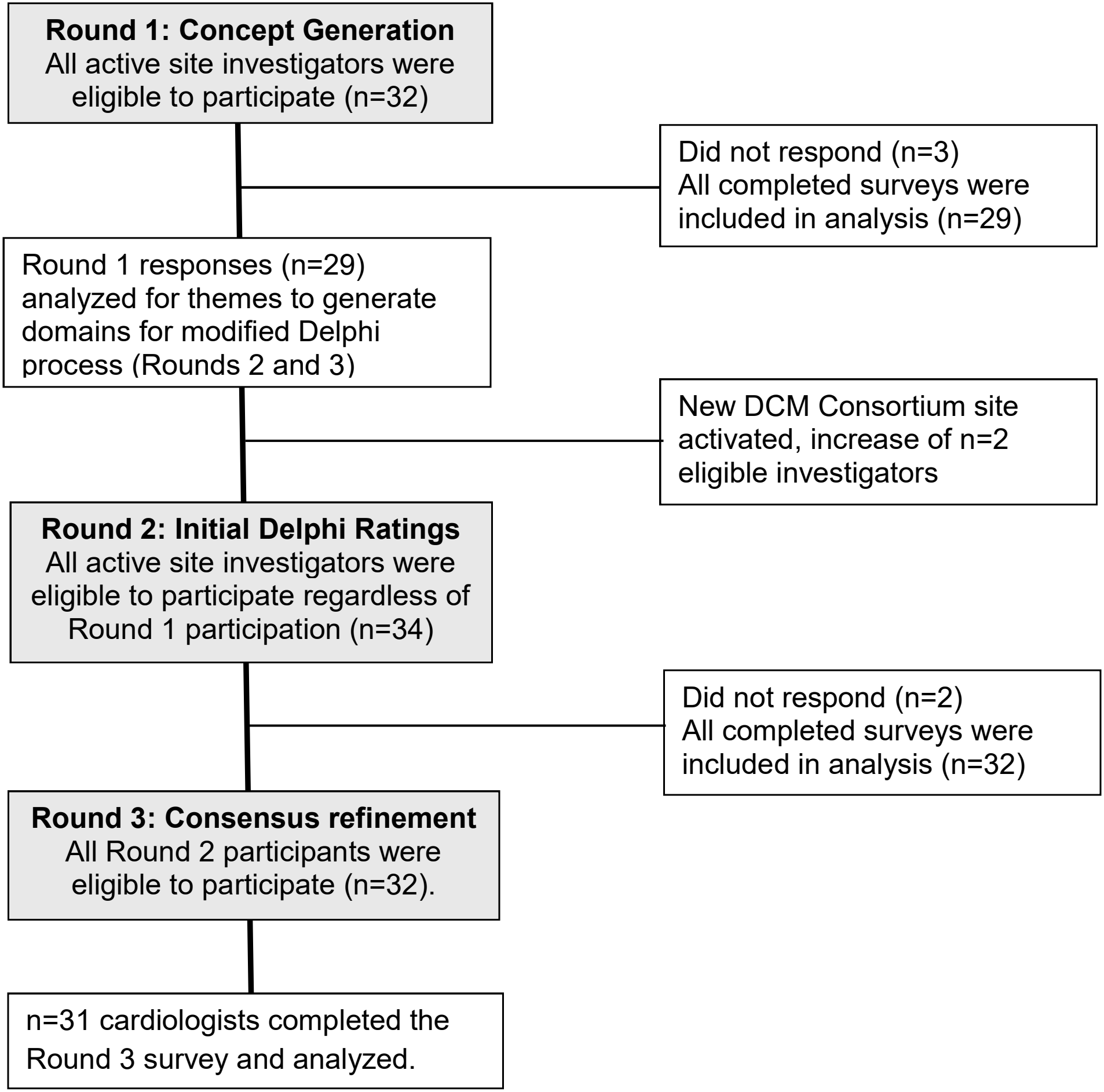
Study design and participant flow diagram

### Participants

Principal investigator and co-investigator physicians, all cardiologists, from 26 U.S.-based sites of the DCM Consortium (Figure S1) were invited to participate in the electronically administered Qualtrics surveys between May to July 2026. Participation was voluntary. All investigators were eligible for the Round 2 survey regardless of Round 1 participation. A new consortium site was activated between Rounds 1 and 2, resulting in two additional investigators being newly eligible for Round 2. Because Round 3 involved reconsideration of prior ratings using controlled feedback, eligibility for Round 3 was restricted to participants who responded to the Round 2 survey (Figure 1). **Round 1: Concept Generation**

The Round 1 survey used open-ended questions to elicit input regarding the necessary functions, resources, processes and infrastructure required to support genetics care delivery at HF centers. Questions explored essential genetics services and program components; the operational structures, resources, and processes necessary to support genetic counseling and testing; criteria for identifying patients appropriate for genetic services; and approaches for measuring implementation of best practices in clinical care. Responses were independently reviewed and coded by two individuals (EJ, SW) using an inductive thematic approach, whereby themes were derived directly from participant open text responses. Recurrent concepts were identified, compared for agreement, and consolidated into similar overarching concepts to identify themes through iterative discussion between coders (Figure S2). Themes were synthesized with findings from prior work^22,23^ to develop domains and candidate statements for inclusion in Round 2 Delphi ratings.

### Round 2: Initial Delphi Ratings

The Round 2 survey instrument included three sections: (1) demographic and practice characteristics, (2) clinical criteria for identifying patients appropriate for genetic evaluation, and (3) Delphi ratings of candidate operational standards arranged across care domains. Candidate operational standards were organized and presented within seven domains: patient identification, genetic evaluation care pathways, genetic testing operations, multi-disciplinary care teams, access to genetic counseling services, post-test management, and family-based care. Participants rated each item using a 7-point Likert scale. Prior to survey administration, investigators defined consensus for inclusion in the final framework as >75% of participants rating an item 6-7 on a 7-point Likert scale. Additional non-Likert items were included to refine definitions of the clinical scope for genetic services at HF centers, establish priorities among related concepts, and solicit other feedback on the proposed final framework.

Clinical criteria items included cardiomyopathy phenotypes, high risk clinical characteristics, age- and sex-related considerations, and family history features that should be used to identify patients for genetic services (Table S3, Figure S3). Because guidance regarding phenotypes that indicate the need for genetic evaluation have been addressed previously,^1,2,4^ this section was included primarily to confirm clinical scope and inform patient identification strategies for a resulting framework.

### Round 3: Consensus refinement

The Round 3 survey included four sections: (1) clinical criteria for identifying patients for genetic evaluation, (2) candidate operational standards across genetics care delivery domains, (3) measurement and program evaluation considerations, and (4) opportunity for final comments, if desired. This final round was designed to facilitate convergence toward consensus through controlled feedback where participants were shown their individual Round 2 responses together with aggregate group response data, including the mean, median, and interquartile range (IQR) for each prior item. All Likert-rated clinical criteria and operational standards items from Round 2 were carried forward to Round 3 regardless of the initial level of agreement. Participants were invited to reconsider each item for a final rating using the same 7-point Likert scale. The questions unique to this Round 3 (Section 3 – measurement and program evaluation considerations) gathered input and perspectives on approaches for measuring and evaluating genetics service delivery in HF centers, asking participants to rank the top three monitoring metrics to evaluate genetic service delivery within a program.

### Analysis

Participant and site characteristics were summarized descriptively for each round and in aggregate. For Likert-scale items, descriptive statistics (mean, median, and IQR) and percentages of participants rating within agreement categories were calculated, applying the prespecified consensus criteria across rating rounds. Clinical indication items, operational standards statements, and program evaluation and utilization metrics were analyzed separately. Final consensus determinations were derived from Round 3 responses. Statements meeting the prespecified consensus threshold were subsequently reviewed for conceptual overlap and shared operational functions. Related statements were consolidated into broader categories according to their primary roles in genetics care delivery into four higher-order groups. The final framework was therefore a derived synthesis of consensus-supported operational components rather than four independently rated categories.

## RESULTS

### Participant Characteristics

In Round 1, 29 of 32 invited participants (91%) completed the survey. With the addition of two new investigators between Round 1 and 2, 34 participants, all cardiologists, were invited to Round 2, of which 32 responded (94% response rate). The 32 respondents in Round 2 were invited to participate in Round 3, of which 31 (97%) responded (Figure 1). Across all rounds, most participating investigators were male (72-79%), White (61-63%) or Asian (38-39%), and non-Hispanic (86-91%). The majority had training in advanced HF and transplantation with or without additional expertise in cardiovascular genetic medicine (81-83%). Participating investigators were highly experienced, with 82-86% reporting more than 10 years of clinical practice (Table 1).

**Table 1.** Participant demographic and practice characteristics by survey round.

| **Characteristic** | **Round 1**<br>(N=29) | **Round 2**<br>(N= 32) | **Round 3**<br>(N=31) |
|---|---|---|---|
| **Sex** |  |  |  |
| Male | 23 (79%) | 23 (72%) | 23 (74%) |
| Female | 6 (21%) | 9 (28%) | 8 (26%) |
| **Race** |  |  |  |
| Native American or Alaskan Native | 0 (0%) | 0 (0%) | 0 (0%) |
| Asian | 11 (38%) | 12 (37.5%) | 12 (39%) |
| African American | 0 (0%) | 0 (0%) | 0 (0%) |
| Native Hawaiian or Pacific Islander | 0 (0%) | 0 (0%) | 0 (0%) |
| White | 18 (62%) | 20 (62.5%) | 19 61% |
| Prefer not to specify | 0 (0%) | 0 (0%) | 0 (0%) |
| **Ethnicity** |  |  |  |
| Hispanic | 3 (10%) | 2 (6%) | 2 (6%) |
| Non-Hispanic | 25 (86%) | 29 (91%) | 28 (90%) |
| Prefer not to specify | 1 (3%) | 1 (3%) | 1 (3%) |
| **Cardiovascular medicine specialty** |  |  |  |
| General cardiology | 1 (3%) | 1 (3%) | 1 (3%) |
| Imaging | 2 (7%) | 2 (6%) | 2 (6%) |
| Advanced heart failure/transplant | 20 (69%) | 22 (69%) | 21 (68%) |
| Cardiovascular Genetics | 2 (7%) | 3 (9%) | 3 (10%) |
| Advanced heart failure/transplant and Cardiovascular genetics | 4 (14%) | 4 (13%) | 4 (13%) |
| **Years in practice** |  |  |  |
| 0-5 years | 0 (0%) | 1 (3%) | 1 (3%) |
| 6-10 years | 4 (14%) | 4 (12.5%) | 4 (13%) |
| 11-15 years | 11 (38%) | 13 (41%) | 13 (42%) |
| 16-20 years | 0 (0%) | 1 (3%) | 0 (0%) |
| >20 years | 14 (48%) | 13 (41%) | 13 (42%) |

### HF patient populations requiring genetic evaluation

The cardiomyopathy phenotypes reaching consensus for genetic evaluation were strongly aligned with current guidelines (Figure 2).^1,2^ Hypertrophic cardiomyopathy, arrhythmogenic cardiomyopathy, DCM, idiopathic and non-ischemic cardiomyopathy, and those with suspected or confirmed amyloidosis achieved 90-100% ratings of 6-7 for degree of importance. Consensus was also reached for inclusion of individuals with peripartum cardiomyopathy (81% rating 6-7). Ratings across consensus-reaching phenotypes increased from Round 2 to 3 demonstrating convergence toward consensus except for peripartum cardiomyopathy that went from 84% to 81%. Expanded results on phenotypes not reaching consensus in addition to high-risk clinical characteristics, age-related, and family history considerations for patient identification criteria are provided in Table S3.

**Figure 2.**
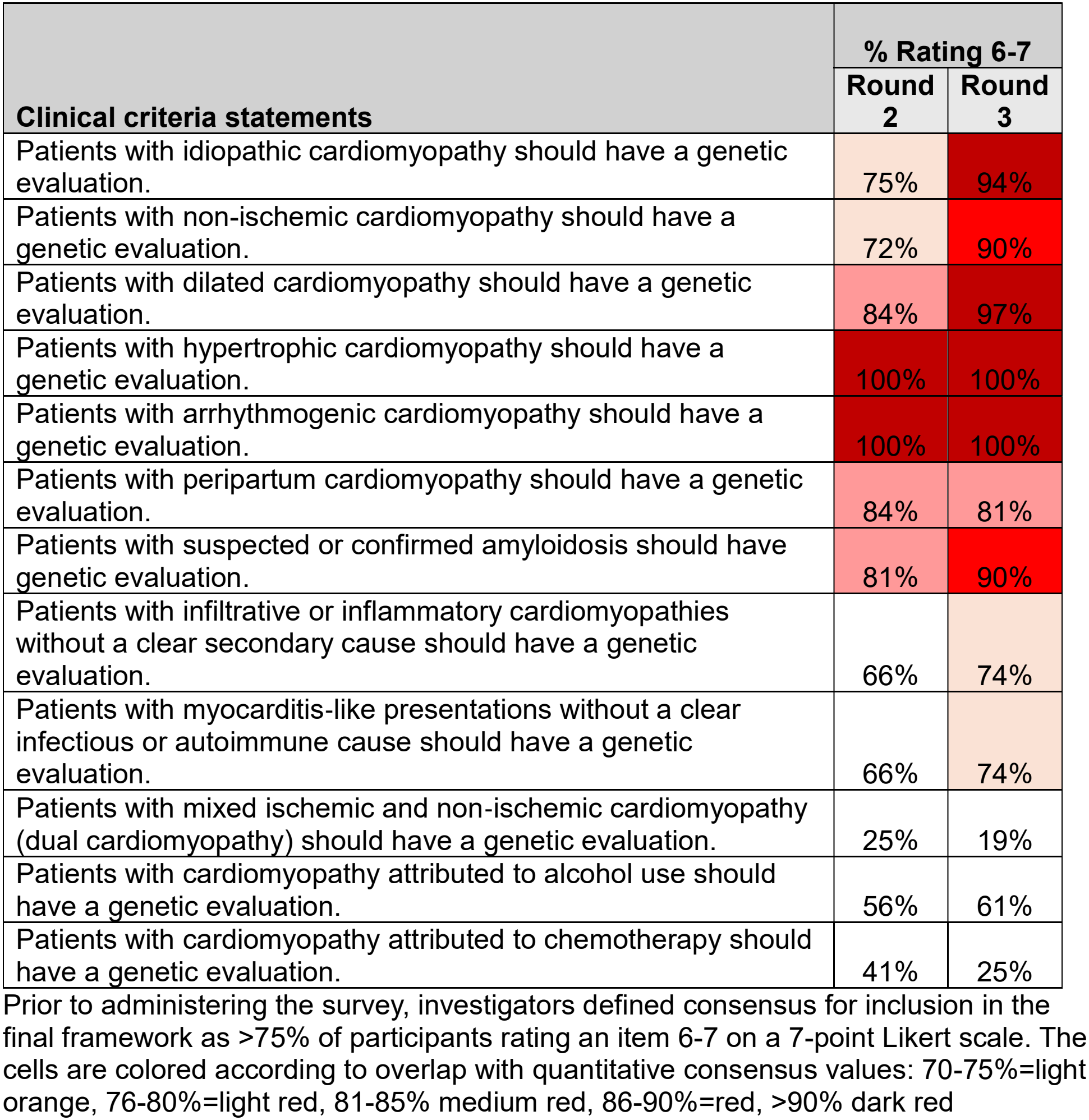
Heat map of patient populations for eligibility of genetic evaluation services at HF centers

### Consensus-derived standards for genetics care delivery

The seven candidate genetic care domains were developed from themes identified in the Round 1 responses (Figure S2) and prior DCM Consortium needs assessments.^22,23^ Within each domain were Delphi-rated statements representing sub-components as potential operational needs to enable a sustainable and equitable practice (Figure 3, Table S2). Consensus-supported standards were identified within all domains.

**Figure 3.**
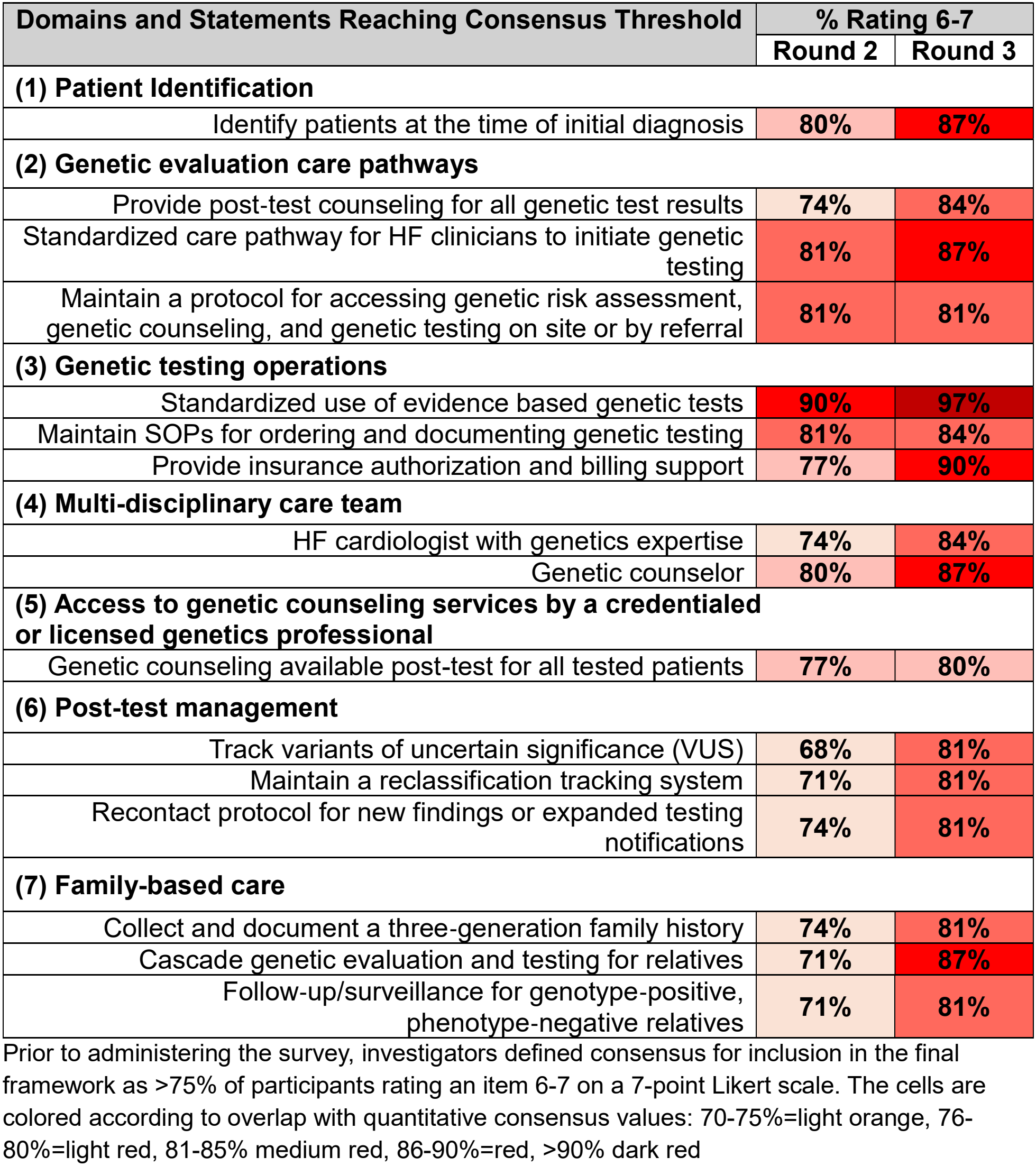
Heat map of consensus-supported operational standards for HF centers across seven genetics care delivery domains

The Delphi-rated statement with the highest rating was “standardized use of evidence-based genetic tests” (97% rating 6-7) closely followed by “provide insurance authorization and billing support” (90% rating 6-7), both within the genetic testing operations domain. By Round 3, 87% of participants rated the following statements as highly (6-7) important: “Identify patients at the time of initial diagnosis” (patient identification domain), “standardized care pathway for HF clinicians to initiate genetic testing” (genetic evaluation care pathways domain), “genetic counselors [on the multidisciplinary team]” (multidisciplinary care team domain), and “cascade genetic evaluation and testing for relatives” (family-based care domain). All statements reaching consensus for genetics care delivery demonstrated increased agreement between

Rounds 2 and 3, showing convergence toward consensus following controlled feedback of aggregate response data.

### Development of the genetics care delivery framework

Following identification of consensus-supported operational statements across seven care domains, conceptually related components were consolidated according to their primary functions in genetics care delivery. The statements were arranged by distinguishing functions of patient identification and appropriate genetic testing, pathways for accessing services, longitudinal risk assessment and management of patients and families, and the specialized expertise needed to deliver genetics care across models. Some components span multiple pillars, reflecting the interdependent nature of these functional components. This synthesis process resulted in four broader categories: Clinical genetic testing (C), Organized care pathways (O), Risk assessment and management (R), and Expertise in cardiovascular genetics (E) (Table 2). Together, these pillars comprise the proposed final framework (CORE), which organizes consensus-supported capabilities into a practical structure for program development (Figure 4).

**Figure 4.**
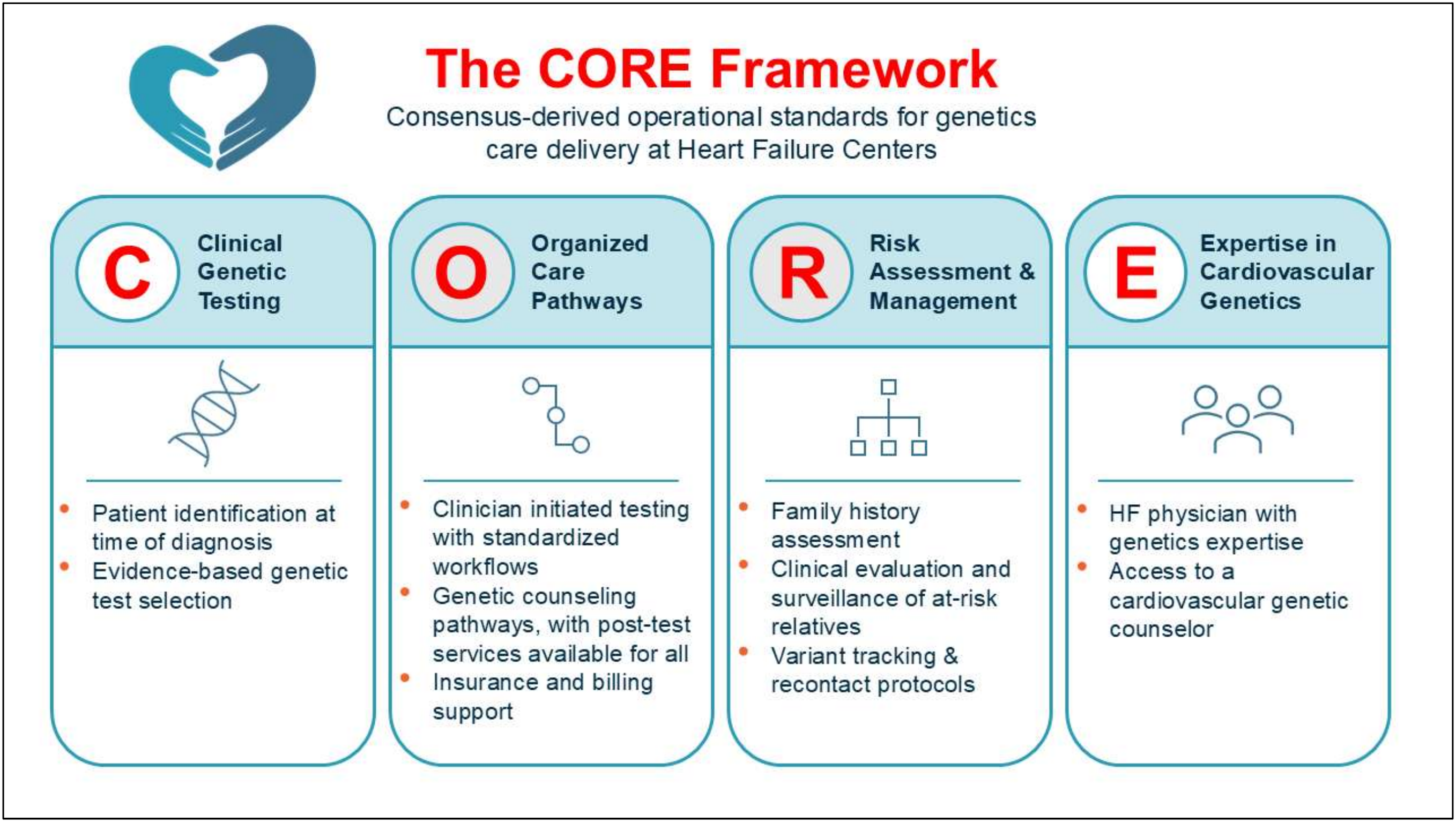
Four pillars of the CORE framework for genetic service delivery at HF Centers

**Table 2.** Mapping of consensus-supported operational components to the four pillars of the CORE Framework.

| **Operational Domain** | **Consensus-Supported Components within each Domain** | **CORE\* Pillar** |
|---|---|---|
| Patient Identification | • Identification of all eligible patients at time of initial diagnosis | C |
| Genetic evaluation care pathways | • Standardized care pathway for HF clinicians to initiate genetic testing<br>• Defined pathways for accessing genetic risk assessment, counseling, and testing internally or by referral | O |
| Genetic testing operations | • Evidence-based test selection<br>• Test ordering and documentation standardization<br>• Insurance and billing support | C, O |
| Multidisciplinary care team | • HF Cardiologist with genetics expertise<br>• Cardiovascular genetic counselor | E |
| Access to genetic counseling services | • Post-test genetic counseling available and offered for all result types (positive, negative, and variants of uncertain significance) | O, E |
| Post-test management | • Variant tracking (including variants of uncertain significance and reclassifications)<br>• Patient recontact protocols for risk assessment and interpretation updates | R |
| Family-based care | • Family history assessment<br>• Cascade genetic evaluation<br>• Surveillance of at-risk relatives | R |

Components were organized according to their primary functions in genetics care delivery. Some components span multiple pillars, reflecting the interdependent nature of functional components. Pillar assignments represent synthesis of consensus supported statements. Pillars were not independently rated by Delphi methodology.
\*Clinical genetic testing for all eligible patients, Organized genetic counseling and care pathways, Risk assessment and management of patients and family members, Expertise in cardiovascular genetics

### Measurement and program evaluation metrics

Four areas for program monitoring were also identified, which included maintenance of important program components, clinical process metrics, equity and access metrics, and outcomes-focused measures. Of the 31 participants in Round 3, the most frequently prioritized concept(s) in each evaluation area, respectively, included access to a genetic counselor, proportion of referred patients who received genetic counseling, race and ethnicity distributions of patients reached, and rate of management changes triggered by genetic results. These exploratory findings are shown in Table 3.

**Table 3.** Highest rated metrics and auditing areas to consider for program evaluation and quality monitoring.

| **Rank** | **Program Components** | **Clinical Processes** | **Equity and Access** | **Quality and Outcomes** |
|---|---|---|---|---|
| **1** | Availability of genetic counseling services through internal or external pathways (69 points) | Proportion of referred patients who receive genetic counseling (66 points) | Distribution of genetic service utilization by patient race and ethnicity (90 points) | Proportion of tested patients with genetics-informed management changes (53 points) |
| **2** | Dedicated cardiovascular genetics expertise - provider type unspecified (57 points) | Proportion of eligible patients who complete genetic testing (35 points) | Distribution of genetic service utilization by patient sex and gender (54 points) | Rate of cascade testing uptake among at-risk relatives (37 points) |
| **3** | Family cascade and clinical screening protocol (21 points) | Proportion of eligible patients with a documented 3-generation family history (22 points) | Distribution of genetic service utilization by patient socioeconomic status, e.g. AHRQ SES Index (14 points) | Time from genetic diagnosis to documented genetics-informed change in clinical management (33 points) |

This table provides responses only for those who responded that monitoring in each respective area was important. Those who selected that it was not important were not asked to rank (n=1 for program components, n=0 for clinical processes, n=1 for equity and access, n=1 for outcomes and quality). Ranking is based on the total points calculated. Points were determined by the rank orderings of top 3 criteria (3 points for top 1, 2 points for top 2, and 1 point for top 3) multiplied by the frequency at each ranking, respectively. The top three with highest cumulative score for each criteria category are shown. AHRQ SES = Agency for Healthcare Research and Quality Socioeconomic Status

## DISCUSSION

Through a modified Delphi process across cardiologist investigators at 26 geographically distributed sites of the DCM Consortium, a consensus-derived framework to guide best practices for genetics care delivery in HF centers was developed. Four key areas were identified: Clinical genetic testing, Organized care pathways, Risk assessment and management, and Expertise in cardiovascular genetics. The pillars of the resulting CORE framework reflected heart failure cardiologist stakeholder consensus regarding the operational capabilities needed to support genetics care delivery within HF centers.

In this context, a HF center refers to a clinical practice, program, or health system section responsible for longitudinal HF disease management^28^ in any care setting (i.e., academic, community, or independent practice). These results extend our prior work that identified focus areas to improve utilization of genetics in the care of patients with DCM and the existing delivery models for cardiovascular genetic services in current clinical practice.^22,23^ The focus areas included variable staffing models, care pathways, genetic counseling resources, and genetic test ordering practices. The CORE framework proposes consensus-supported operational capabilities that all HF centers can adopt to guide development of high-quality genetic service models, regardless of how individual institutions organize or deliver these services within their internal environments.

The proposed framework reflects an evolution seen in areas beyond cardiovascular disease where precision medicine has been successful. In hereditary cancer, the NCCN^11,12^ and CoC^13^ have defined requirements for hereditary cancer risk assessment and genetics expertise for accredited programs. These efforts have facilitated the transition of genetic services from a specialized offering to a routine component of cancer care. While a prior American Heart Association statement outlined best practices for specialized cardiovascular genetics program development^18^ and cardiovascular genetics guidelines established clinical indications for genetic evaluation,^1–4^ CORE extends this work by defining consensus-supported operational capabilities that can be implemented across diverse HF care models to support broader integration of genetic services into routine care.

With device, medication, risk stratification, advanced therapy, and other management decisions now being informed by genetic diagnoses,^22,29–34^ standards for HF centers to ensure that patients benefit from advancements in personalized care and therapies are essential. Notably, consensus-supported components identified in this process, e.g., access to genetics professionals and defined care pathways, closely mirror elements of the broadly adopted CoC standards,^13^ a parallel that reinforces the importance of organizational infrastructure for integrating genetics into routine clinical practice.

CORE emphasizes capabilities rather than prescribing a single “one-size-fits-all” approach. Stronger consensus was observed for functions that should be available to patients and families than for the precise staffing structures or details of the care pathway configurations, making the results here adaptable to diverse centers and models. Centers may achieve these capabilities through embedded genetic counselor-cardiologist genetics programs, traditional referral pathways, telehealth models, collaborative multidisciplinary clinics, or other innovative approaches. The goal of the framework is not uniformity of structure, but consistency in the functions and resources needed to enable access to increasingly important genetic services.

Electronic health record (EHR) systems may provide opportunity to support implementation of aspects of the CORE framework capabilities, such as systematic identification of patients who warrant genetic evaluation within HF programs. The consensus-supported phenotypes for inclusion in patient identification efforts identified herein may inform development of automated EHR-based triggers to facilitate consistent patient identification at the time of diagnosis rather than relying on clinician-initiated referral-based systems alone. Additional applications could include variant reclassification tracking and alerts, prompts for updated genetic testing when indicated, and automated reminders for longitudinal surveillance of those at genetic risk.

However, the feasibility and effectiveness of EHR-based approaches, including impact on clinical workflows and alert burden, will require evaluation.

With broad implementation of the CORE framework, approaches to evaluate program performance and to identify opportunities for quality improvement will be needed. While establishing performance benchmarks was not a primary objective of this process, input was gathered in the final round (Round 3) to explore candidate areas for program measurement and monitoring, which included access to genetics expertise, clinical processes, equity, and patient management outcomes. These candidate measures will require further assessment before adoption as quality benchmark metrics.

Future work will also be needed to assess whether HF centers are following best practices in genetics care delivery.

External factors including patient financial barriers, variable reimbursement for genetic services, and privacy regulations within the U.S. healthcare system continue to complicate the delivery of clinical genetics and family-based care.^3,35,36^ Cascade genetic evaluation requires coordination across multiple at-risk relatives and institutions, and challenges are frequently encountered in obtaining records and sharing genetic information among those at risk.^37–39^ Consistent with these barriers, participants identified cascade family evaluations, longitudinal tracking of variant updates, and protocols for recontact following clinically relevant updates^40,41^ among the areas requiring institutional support. These variant updates may include reclassifications, newly recognized gene-disease associations, or advances in technologies that warrant updated testing. Scalable approaches for long-term genetic data management, recontact, and family notification remain an unmet need. This challenge is particularly relevant in patients with advanced HF, where variant interpretation may evolve over years and individuals may die before clinically important updates become available to surviving at-risk relatives. Future work should evaluate system-level solutions to support these functions while preserving privacy and maintaining regulatory compliance.

Although the CORE framework identifies consensus-supported capabilities for cardiovascular genetics care delivery in HF centers, the optimal approaches to achieve these capabilities remain unclear. Future research will be needed to evaluate implementation strategies across diverse practice settings and to determine the most effective approaches for achieving sustainable, equitable, and accessible integration of genetic evaluations into routine clinical care. Additional work is also needed to understand how the proposed framework can be operationalized across variable care models and institutional infrastructures while maintaining its intended functions and goals of routinely providing genetic evaluations to all eligible patients treated in HF centers.

This study has limitations. Delphi methodology reflects structured expert consensus, does not represent empirical evidence of effectiveness, and the proposed framework has not been prospectively evaluated. Participants were limited to cardiologist investigators of U.S.-based DCM Consortium sites with interest and experience in DCM and cardiovascular genetics, potentially limiting generalizability to other perspectives and practice settings. In addition, although the proposed framework identified consensus-supported operational capabilities, it did not establish specific implementation strategies or performance benchmarks. Future research is needed to evaluate feasibility, effectiveness and adaptability of CORE across diverse healthcare environments.

## CONCLUSIONS

The consensus-derived CORE framework identified key operational capabilities to enable genetics care delivery within HF centers. By emphasizing operational capabilities rather than prescribing a specific model, CORE seeks to provide an adaptable roadmap for genetics program development in a HF center. Future work is needed to evaluate CORE implementation strategies across diverse institutional settings and to determine its impact on genetic service utilization and patient outcomes.

## Data Availability

Data can be made available upon reasonable request.

## SUPPLEMENT

- Supplemental Material

- Survey instruments (Rounds 1, 2, and 3)
- Supplemental Tables

- Table S1. Conducting and Reporting Delphi Study checklist
- Table S2. Expanded Delphi rating results
- Table S3. High risk clinical and family history features
- Supplemental Figures

- Figure S1. Site map for all participating PIs
- Figure S2. Round 1 thematic coding tree
- Figure S3. Early diagnosis age threshold by patient sex for identification for DCM genetic evaluation

